# Comparative Genetic Epidemiology of Co-Endemic *Plasmodium falciparum* and *Plasmodium vivax* Across Heterogeneous Transmission Settings in Ethiopia

**DOI:** 10.64898/2026.12.24.26371050

**Authors:** Catherine C. Gorman, Heven Sime, Jacob M. Sadler, Abeba Geberetsadik, Mahelet Tesfaye, Gutema J. Muleta, Bacha Mekonen, Girma Zerefaw, Dinkenesh Chalchisa, Christopher M. Hennelly, Bokretsion G. Brhane, Jeffrey A. Bailey, Jonathan B. Parr, Getachew Tolera, Geremew Tasew, Ashenafi Assefa, Abebe A. Fola, Jonathan J. Juliano

## Abstract

Genomic metrics such as infection complexity and parasite relatedness are increasingly used to infer malaria transmission dynamics, yet their interpretation across co-endemic *Plasmodium* parasite species remains poorly understood. We analyzed 276 *Plasmodium falciparum* and 270 *Plasmodium vivax* infections collected from four geographically distinct sites in Ethiopia between 2015 and 2021 using multiplex amplicon sequencing. Across species, we integrated measures of complexity of infection (COI), genetic diversity, population structure, identity-by-descent (IBD) relatedness, and antimalarial resistance markers. Although *P. vivax* generally exhibited greater within-host complexity than sympatric *P. falciparum*, COI varied substantially across locations and did not consistently correspond with expected transmission intensity. Analyses of parasite relatedness revealed species-specific patterns. *P. falciparum* populations remained genetically connected across geographically separated sites, despite evidence of localized differentiation in Pawe, western Ethiopia, where genetic diversity was highest (*H_E_* = 0.59 versus 0.35–0.38 elsewhere). In contrast, highly related *P. vivax* parasites formed increasingly geographically restricted clusters, with no apparent between-site connectivity at IBD≥0.50. Temporal analyses further identified marked changes in parasite population structure, including a decline in near-identical *P. falciparum* infections in Metehara site from 40.7% in 2015 to 4.4% in 2020/2021 (IBD≥0.90). Resistance-associated variants also displayed substantial spatial heterogeneity, including the *pfk13* R622I mutation in 47.5% of infections in Hamusit, northern Ethiopia, but not at other sites, while *pvmdr1* F1076L was fixed across sites and other *pvmdr1* and *pvdhps* variants varied geographically. Together, these findings show that co-endemic malaria species generate fundamentally different genomic signatures of transmission and connectivity, suggesting that species-specific traits may shape parasite diversity, relatedness, and population structure estimates.

## INTRODUCTION

Genomic surveillance provides measures of genetic diversity, relatedness, and population connectivity that can help characterize infectious disease transmission^1,2^. However, interpreting these metrics depends on how pathogen biology shapes genetic variation within and among hosts^1,3,4^. For malaria, complexity of infection (COI), the measure of the estimated number of infecting malaria strains within a host, has often been proposed as a genomic measure of transmission intensity^5^. Other measures, such as population diversity and pairwise relatedness, may correlate with transmission intensity, but they may also capture distinct biological processes across different temporal and spatial scales^6–8^.

Comparing co-endemic *P. falciparum* and *P. vivax* allows us to examine how local transmission conditions influence parasite population genetics^9–11^. Despite sharing vectors, hosts, and environments, the two species differ fundamentally in their biology. Most notably, *P. vivax* can relapse from dormant liver-stage hypnozoites, generating recurrent blood-stage infections independent of contemporary mosquito transmission^12^. Consequently, similar levels of malaria incidence or prevalence may not reflect equivalent COI, genetic diversity, or parasite relatedness between species^10^. Although COI and polyclonality (the proportion of infections containing multiple clones) can reflect transmission intensity, their relationship with transmission is likely not universal. Previous studies show that *P. vivax* exhibits greater complexity and diversity than *P. falciparum*^10,13^. However, comparative genetic analyses of co-endemic species remain limited, making it unclear whether commonly used genomic surveillance measures provide concordant or contrasting views of transmission across species^1,10,13^. For *P. vivax*, relapse, persistent asymptomatic infections, and repeated infections can combine to maintain genetically complex infections, even as local transmission declines^14^. In contrast, declining or highly focal *P. falciparum* transmission may generate increasingly related parasite populations and localized transmission clusters^15^. Thus, using COI directly as a proxy for transmission intensity without accounting for parasite species and biology may obscure important epidemiological differences.

Comparing infection complexity and parasite relatedness in co-endemic populations can reveal whether species-specific differences extend beyond individual infections. Pairwise genetic relatedness and networks of highly related infections can reveal patterns of recent shared ancestry, localized transmission, and parasite connectivity that COI alone cannot capture ^5,16^. Integrating within-host complexity with between-host genetic relatedness therefore provides a more comprehensive understanding of parasite population structure and transmission dynamics.

Ethiopia’s sustained co-circulation of *P. falciparum* and *P. vivax* provides an opportunity to characterize both species within shared epidemiological settings ^17^. While malaria cases declined from 5.2 million in 2004 to 1.0 million in 2018, they increased to approximately 2.6 million in 2022 and nearly 10.3 million cases, with 1,342 deaths, in 2024^18^. Cases continued to rise in 2025, reaching 12.4 million^19^. Beyond these temporal fluctuations, malaria transmission remains spatially heterogeneous, shaped by climate, vector ecology, population movement, conflict, health-service disruptions, and access to control interventions. This combination of temporal changes and spatial heterogeneity provides an important context for investigating how the two parasite species differ in their population genomic characteristics. The recent resurgence further underscores the importance of characterizing the population genomics of both species to inform malaria surveillance and control strategies ^20,21^. However, limited understanding of how local transmission conditions and control interventions shape within-host complexity and between-host genetic relatedness makes it difficult to determine whether the two species respond similarly to changes in transmission or exhibit distinct genomic signatures^1^.

We hypothesized that differences in parasite biology would produce distinct genomic patterns of transmission in *P. falciparum* and *P. vivax*. Using highly multiplexed amplicon sequencing, we integrated measures of COI, genetic diversity, population structure, parasite relatedness, and antimalarial resistance variation across co-endemic *P. vivax* and *P. falciparum* populations in different transmission settings in Ethiopia. We asked whether these metrics provide concordant views of transmission or reveal species-specific patterns of population connectivity and evolutionary change. We also assessed drug resistance-associated variation to determine whether spatial population structure coincided with geographically heterogeneous distributions of clinically relevant parasite variants.

## METHODS

### Study design and sample selection

This retrospective study used archived dried blood spot (DBS) samples collected from patients at four geographically and epidemiologically distinct malaria-endemic sites in Ethiopia: Hamusit, Metehara, Pawe, and Secha Health Centers (**Table 1**). Samples represented six site–period collections spanning 2015–2021, enabling geographic comparisons across four sites and temporal comparisons at Metehara and Secha (**Supplementary Table S1**). Malaria infections were initially diagnosed by microscopy, and participants provided informed consent before sample collection. Samples collected in 2017 and 2020/2021 were stored at −20°C, whereas those collected in 2015 were stored at room temperature until DNA extraction. The *P. falciparum* and *P. vivax* sample sets had comparable sex distributions, median ages, and parasitemia levels (**Table 1**).

**Table 1.** Demographic and epidemiological characteristics of malaria samples by species.

| **Characteristic** | ***P. falciparum***<br>N = 276<sup>1</sup> | ***P. vivax***<br>N = 270<sup>1</sup> |
|---|---|---|
| 2015 | 44 (16%) | 86 (32%) |
| 2017 | 78 (28%) | 103 (38%) |
| 2020/21 | 154 (56%) | 81 (30%) |
| **Collection Site** |  |  |
| Hamusit Health Center | 67 (24%) | 25 (9.3%) |
| Metehara Health Center | 83 (30%) | 95 (35%) |
| Pawe Health Center | 52 (19%) | 13 (4.8%) |
| Secha Health Center | 74 (27%) | 137 (51%) |
| **Age** | 20 (15, 32) | 20 (14, 27) |
| **Sex** |  |  |
| Female | 111 (40%) | 107 (40%) |
| Male | 165 (60%) | 163 (60%) |
| **Parasitemia** | 7,820 (3,440, 16,320) | 8,000 (3,660, 13,000) |

<sup>1</sup> n (%); Median (Q1, Q3)

### Modeled malaria transmission intensity

Site-level transmission intensity was characterized using modeled malaria incidence estimates (cases per 1,000 population per year) obtained from the Malaria Atlas Project for all four health centers, extracted for the calendar year of each sample collection (last accessed 18 December 2026).^22^ The average API for 225 km^2^ surrounding each health center was calculated for each site/year pair.

### DNA extraction and molecular species confirmation

Three 6-mm dried blood spot (DBS) punches were placed in a 1.5-mL microcentrifuge tube, and DNA was extracted using the Chelex-Tween method ^23^. Parasite detection and species identification were performed using quantitative PCR (qPCR) assays targeting the *Plasmodium* genus-specific sequence (GENUS), the *P. falciparum* var gene acidic terminal sequence (varATS; *Pfvar*), and the *Plasmodium* spp. 18S ribosomal RNA gene (*Pspp18S*), with human ribonuclease P (*RNaseP*) serving as an internal control ^23^. Assay details are provided in **Supplementary Table S2**. Samples were classified as positive if cycle threshold (Ct) values ranged from 10 to 35 for both GENUS and *RNaseP*, and for either *Pfvar*, *Pspp18S*, or both. Negative samples and those containing non-target species were excluded from subsequent analyses

### *P. falciparum* MAD4HatTeR sequencing and haplotype calling

We characterized *P. falciparum* samples using the MAD4HatTeR (Multiplex Amplicons for Drug, Diagnostic, Diversity and Differentiation Haplotypes using Targeted Resequencing) amplicon sequencing platform (Paragon Genomics, Fremont, CA) ^24^. The panel includes a total of 170 targets (pool D1.1; contains microhaplotypes (n=165) and *Plasmodium* species identification (n=5)) and 47 targets (pool R1.2) for characterizing key antimalarial drug-resistance markers, including *pfk13, pfcrt, pfmdr1, pfdhps,* and *pfdhfr*, *Plasmodium spp*. identification, and immune-related targets^24,25^. Samples were run with negative controls (molecular-grade water) and positive controls (100 parasite/μL 3D7 genomic DNA; MRA-102G, MR4, BEI Resources, Manassas, VA). Prepared libraries were pooled in equal 6 μL volumes. Following library quality control via the Agilent High Sensitivity D1000 ScreenTape assay (**Supplementary Figure S1, S2; Supplementary Table S3**), pooled libraries were sequenced on an Illumina NextSeq 2000 (150bpX2) using the SP sequencing kit (Agilent Technologies, Santa Clara, CA; Illumina, Inc., San Diego, CA, USA). Demultiplexed sequence reads were processed using the SeekDeep pipeline to identify and quantify within-sample haplotypes at each locus.^26^ Population-genetic analyses leveraged the 165 diversity loci, and drug-resistance loci were analyzed separately. We retained minor haplotypes that occurred at >2% within-sample frequency and were supported by ≥25 reads.

### *P. vivax* vivaxGEN microhaplotype sequencing and haplotype calling

We characterized *P. vivax* infections using the vivaxGEN microhaplotype panel, comprising 93 population-informative microhaplotype loci, four drug resistance targets, and one species confirmation marker ^27^. Samples were run with negative controls (molecular-grade water) and positive controls (100 parasite/μL high-quality positive sample DNA). Library quality control was assessed as previously described via the Agilent High Sensitivity D1000 ScreenTape assay, and samples were sequenced on the Illumina NextSeq 2000 (150bpX2) (Agilent Technologies, Santa Clara, CA; Illumina, Inc., San Diego, CA, USA). We processed sequence data using the vivaxGEN MicroHap pipeline to generate the input haplotype files used for downstream population-genetic analyses^27,28^.

### Complexity of infection and population genetic diversity

Complexity of infection (COI) and population genetic diversity were estimated separately for *P. falciparum* and *P. vivax* using filtered population-informative microhaplotype markers, excluding drug-resistance loci. For *P. falciparum*, 165 of the 170 diversity loci in the MAD4HatTeR panel were considered for analysis. Consistent quality-control thresholds were applied across species, requiring a minimum locus depth of 25 reads, at least five supporting reads per haplotype, and a minimum within-sample haplotype frequency of 2%. For *P. falciparum*, samples with ≥124 of 165 diversity loci successfully genotyped (≥75% completeness) were retained (**Figure S3)**, whereas *P. vivax* samples required ≥70 of 93 loci (≥75% completeness) (**Figure S4)**. For both species, haplotype filtering required a minimum locus depth of 25 reads, ≥5 supporting reads per haplotype, and ≥2% within-sample haplotype frequency. Sample-level metadata, sequencing quality metrics, and COI estimates are provided in **Supplementary Tables S4** (*P. falciparum*) and **S5** (*P. vivax*). COI was estimated using the dcifer R package ^29,30^. Infections with COI = 1 were classified as monoclonal, whereas those with COI >1 were classified as polyclonal. COI and the proportion of polyclonal infections (polyclonality) were summarized by species, study site, and sampling period.

Population genetic diversity was quantified using expected heterozygosity (*He*), calculated from locus-specific haplotype frequencies and summarized by species, site, and sampling period. Temporal changes were additionally assessed within Metehara and Secha, where multiple sampling periods were available. Because marker composition differed between panels, cross-species comparisons emphasized relative spatial and temporal patterns.

### Pairwise relatedness and IBD

Pairwise identity-by-descent (IBD) was estimated separately for *P. falciparum* and *P. vivax* using dcifer in R, accounting for infection-specific COI. Both monoclonal and polyclonal infections were included to minimize potential selection bias arising from differences in polyclonality across species and study sites. Analyses were restricted to quality-filtered diversity markers (165 MAD4HatTeR loci for *P. falciparum* and 93 vivaxGEN microhaplotypes for *P. vivax*), excluding drug-resistance loci. To minimize spurious relatedness estimates arising from insufficient marker overlap, pairs were required to share at least 75% of jointly genotyped diversity loci (≥124 for *P. falciparum* and ≥70 for *P. vivax*). Pairwise IBD estimates were summarized by species, study site, and sampling period. Relatedness networks were constructed with infections as nodes and related pairs as edges to assess parasite clustering and within- and between-site connectivity at different IBD thresholds. To assess the robustness of the observed relatedness patterns to differences in infection complexity, sensitivity analyses were performed using only monoclonal infections (COI = 1) for both species.

### Antimalarial drug-resistance prevalence analysis

Drug-resistance markers were analyzed separately from the diversity loci used for COI and relatedness estimation. For *P. falciparum*, resistance-associated variants captured by MAD4HatTeR were extracted from the processed sequencing data and analyzed in R. These included variants in the kelch 13 (*pfkelch13*), chloroquine resistance transporter (*pfcrt*), multidrug resistance protein 1 (*pfmdr1*), dihydrofolate reductase (*pfdhfr*), and dihydropteroate synthase (*pfdhps*) genes. For *P. vivax*, resistance-associated candidate markers represented in the sequencing panel were similarly extracted and analyzed in R, including variants in the dihydropteroate synthase (*pvdhps*) and multidrug resistance protein 1 (*pvmdr1*) genes. For each variant, prevalence was calculated using the number of successfully genotyped infections at that locus as the denominator. Allele frequencies were summarized by collection site and sampling period, with 95% confidence intervals where appropriate.

## RESULTS

### Study population and distribution of *P. falciparum* and *P. vivax* samples

We used archived dried blood spot samples collected from four geographically and epidemiologically distinct malaria-endemic sentinel sites in Ethiopia—Hamusit, Metehara, Pawe, and Secha to investigate the comparative genomic epidemiology of sympatric Plasmodium falciparum and *P. vivax* (**Figure 1A**). Initial molecular species assays identified 262 *P. falciparum* mono-infections, 239 *P. vivax* mono-infections, and 31 mixed-species infections. Samples negative for malaria parasites or containing non-target *Plasmodium* species were excluded, while mixed infections were considered according to species-specific assay inclusion criteria. Overall, 276 *P. falciparum* samples were processed using the MAD4HatTeR assay, comprising 67 from Hamusit, 83 from Metehara, 52 from Pawe, and 74 from Secha (**Figure 1B**). An additional 270 *P. vivax* samples were processed using the vivaxGEN microhaplotype assay, comprising 25 from Hamusit, 95 from Metehara, 13 from Pawe, and 137 from Secha (**Figure 1C**). These totals represent samples processed for sequencing before downstream analysis-specific quality-control filtering. Sequencing coverage was parasite-density-dependent for both panels (**Figure S5**).

**Figure 1.**
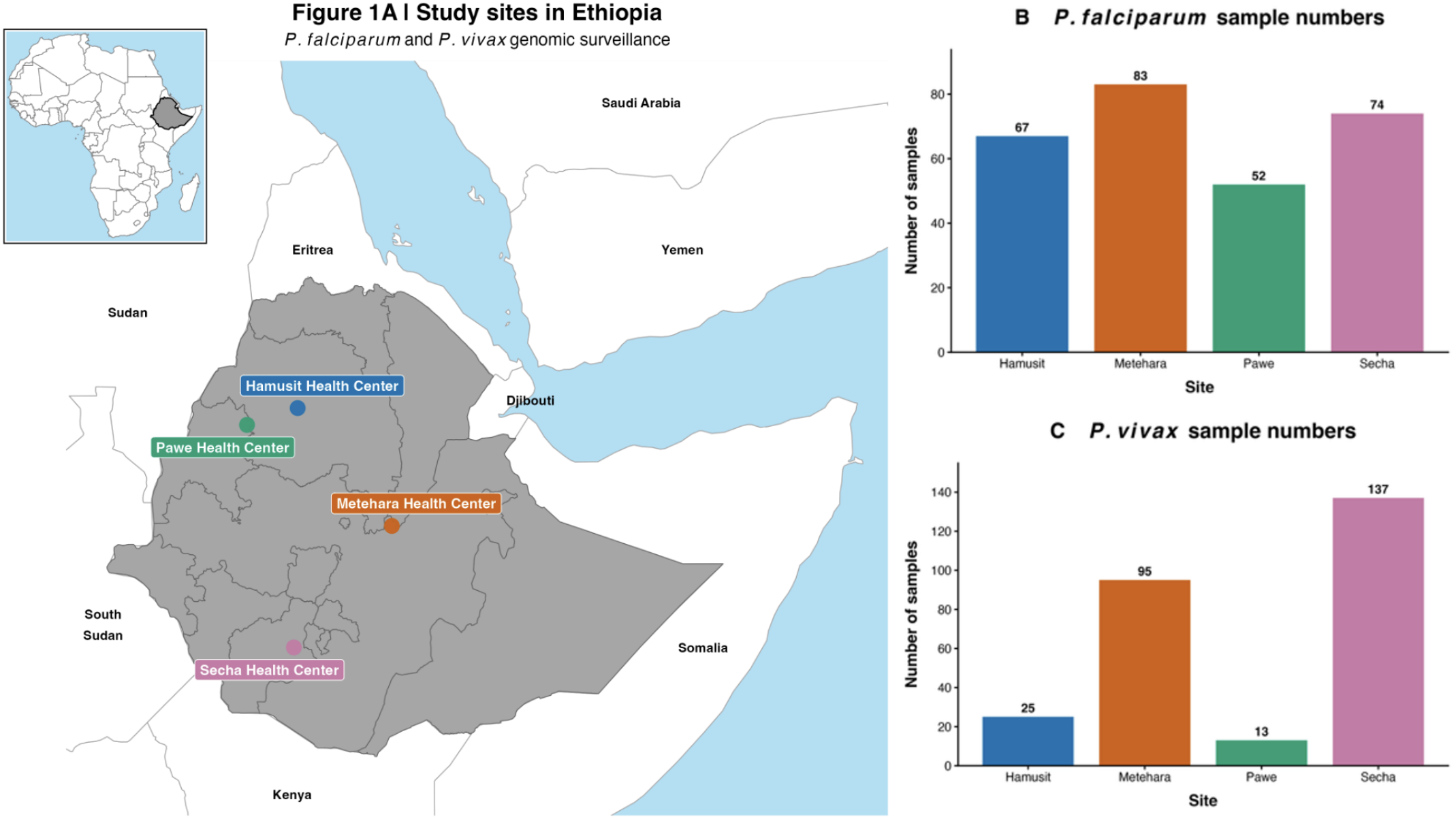
Geographic distribution of study sites and malaria samples in Ethiopia. (A) Map showing the four study sites and Ethiopia’s location within Africa. (B, C) Number of *P. falciparum* (n = 276) and *P. vivax* (n = 270) samples processed for sequencing, respectively. Site colors are consistent across panels, and sample counts represent totals before quality-control filtering.

### Modeled transmission intensity varied across sites without forming a simple gradient

Modeled annual parasite incidence (API) estimates for the year of each collection spanned 50.1 to 110.7 cases per 1,000 population per year (**Table 2**). Secha had the highest incidence (110.7 in 2020, up from 60.7 in 2017), and Metehara the second highest (102.0 in 2015, declining to 70.1 in 2020), followed by Pawe (67.5 in 2017), and Hamusit (50.1 in 2020).

**Table 2.** Modeled malaria transmission intensity.

| **Site** | **Year sampled** | **API (per 1,000)** |
|---|---|---|
| Secha | 2020 | 110.7 |
| Metehara | 2015 | 102.0 |
| Metehara | 2020 | 70.1 |
| Pawe | 2017 | 67.5 |
| Secha | 2017 | 60.7 |
| Hamusit | 2020 | 50.1 |

### COI provides discordant signals of transmission across species and sites

Within-host parasite complexity varied substantially by species and sampling site (**Figure 2**). *P. vivax* infections were frequently polyclonal across all four sites, ranging from 53% in Metehara to 79% in Hamusit. In three of the four sites, polyclonality was higher in *P. vivax* than in sympatric *P. falciparum*. Metehara was a notable exception, where *P. falciparum* exhibited the highest proportion of polyclonal infections (84%) among the four sites, compared with 53% for *P. vivax*. Despite this high frequency of polyclonal infections, within-host complexity in *P. falciparum* remained low in Metehara, with 98.1% (51/52) of polyclonal infections containing only two clones and a single infection containing three clones. Across the four sites, COI distributions revealed substantial within-site heterogeneity, with *P. vivax* infections containing up to six distinguishable clones compared with four for *P. falciparum*. Together, these findings show that the relative complexity of *P. vivax* and *P. falciparum* infections depends on site and that a high proportion of polyclonal infections does not necessarily correspond to greater within-host parasite complexity.

**Figure 2.**
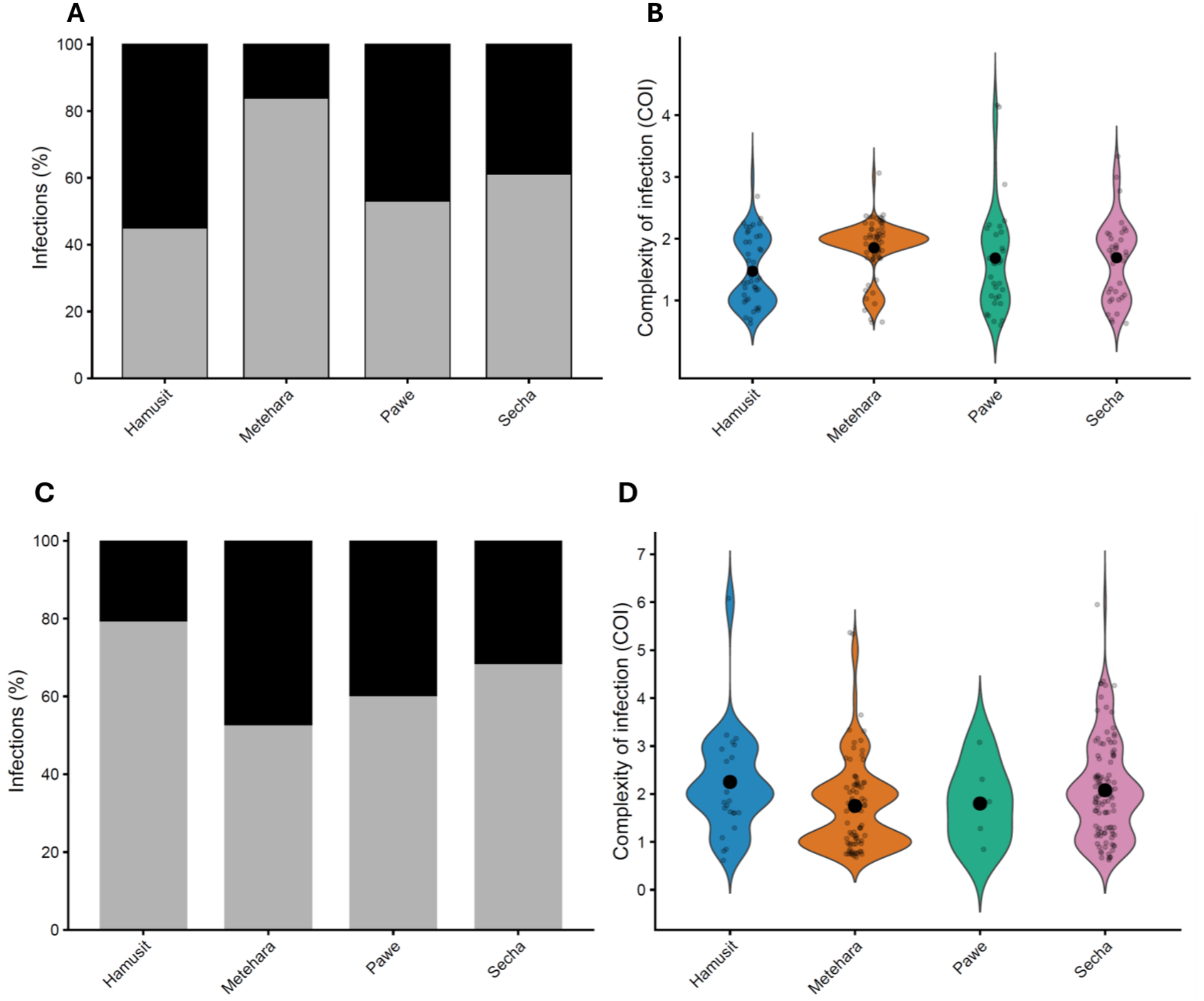
Spatial variation in within-host infection complexity of *P. falciparum* and *P. vivax* across Ethiopian study sites. (A, C) Proportions of monoclonal (black) and polyclonal (gray) infections for *P. falciparum* (A) and *P. vivax* (C). (B, D) Distributions of complexity of infection (COI) for *P. falciparum* (B) and *P. vivax* (D). Violin plots show COI distributions, individual points representing infections, and black points indicating mean COI. Site colors are consistent across species. Polyclonal infections were defined as COI >1.

Year-stratified analyses revealed temporal variation in infection complexity (**Figure S6**). In Secha, mean *P. vivax* COI increased from 1.98 in 2017 (n = 61) to 2.21 in 2020/21 (n = 43), with polyclonality increasing from 62.3% to 76.7%. *P. falciparum* also showed variation in COI across collection periods, although patterns differed by site. In Metehara, the high proportion of polyclonal *P. falciparum* infections was consistently observed across both sampling periods (90.0% in 2015 and 78.1% in 2020/21), with no statistically significant difference between periods. Overall, these findings highlight spatial and temporal heterogeneity in infection complexity across co-endemic species. Temporal comparisons, however, should be interpreted cautiously given the unequal sample sizes across collection periods

### Population-level genetic structure reveals patterns not captured by COI

We examined whether population-level diversity and structure revealed clearer spatial or temporal organization, using expected heterozygosity (*H_E_*) and principal component analysis (PCA) of microhaplotypes (**Figure 3**). In *P. falciparum*, Pawe exhibited the highest mean *H*e (approximately 0.59), followed by Metehara (0.38), Secha (0.37), and Hamusit (0.35) (**Figure 3A**). In contrast, *P. vivax* maintained relatively high diversity across study sites, with mean *H*e ranging from approximately 0.49 in Secha to 0.55 in Hamusit and Pawe (**Figure 3C**).

**Figure 3.**
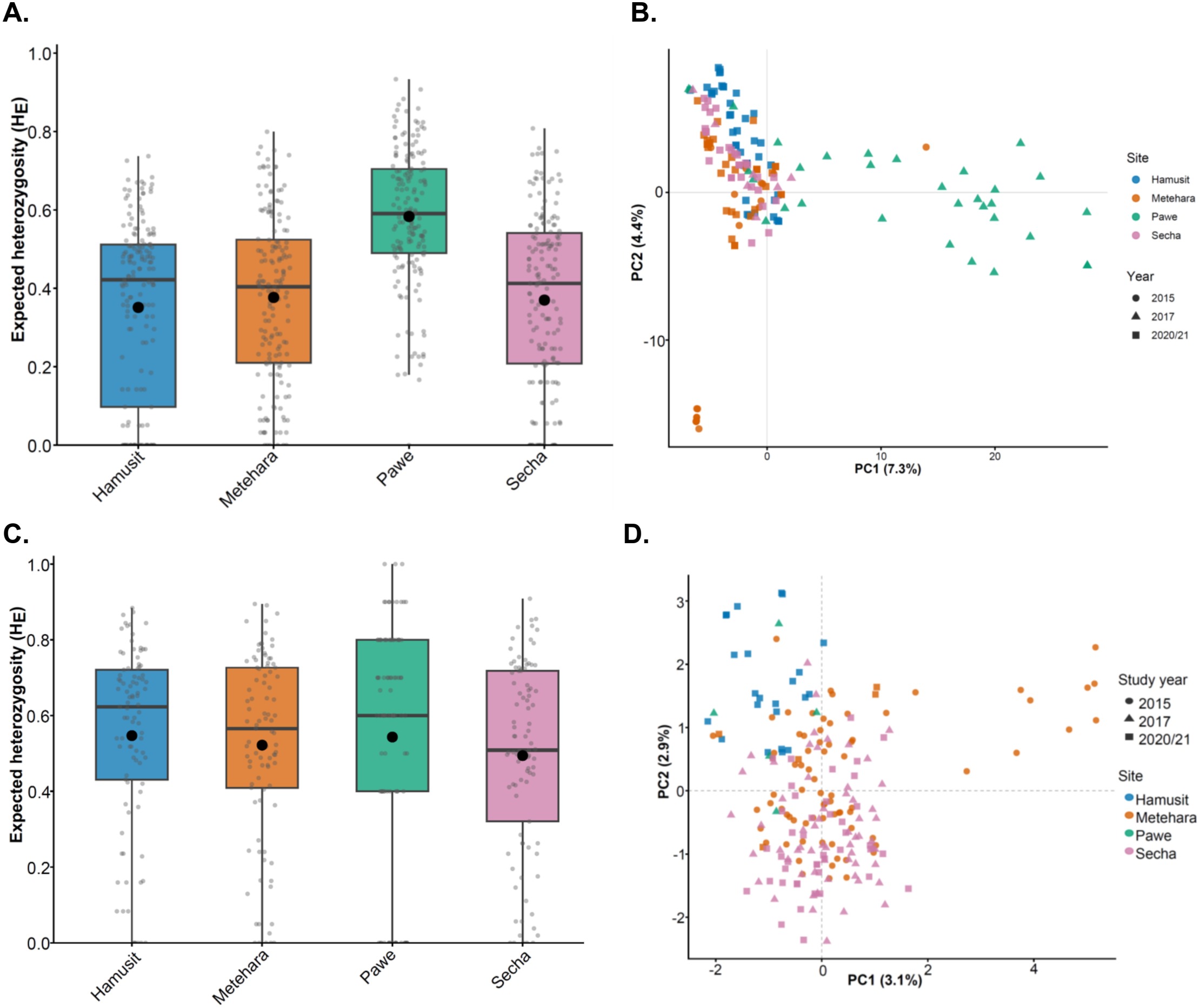
Genetic diversity and population structure of *P. falciparum* and *P. vivax* in Ethiopia. (A,C) Site-specific expected heterozygosity (*H_E_*) for *P. falciparum* and *P. vivax*, respectively. Points represent individual loci, boxplots summarize their distributions, and black dots indicate mean HE. (B,D) Principal component analyses of multilocus genotypes for *P. falciparum* and *P. vivax*, respectively. Colors indicate study sites and shapes indicate collection periods. Percentages on PCA axes represent explained genetic variance.

PCA revealed variation in the distribution of infections across sites and sampling periods. *P. falciparum* exhibited localized geographic differentiation, particularly in Pawe, where samples extended along PC1 (7.3% of variance), while most other samples clustered more closely together (**Figure 3B**). In contrast, *P. vivax* showed a more dispersed distribution across PCA space, with substantial overlap among study populations and some variation across sampling periods. Notably, a subset of Metehara samples collected in 2015 extended along positive PC1, although considerable overlap remained with samples from other sites and sampling periods (**Figure 3D**). The first two components explained 3.1% and 2.9% of the variance, respectively. Together, these findings indicate localized geographic differentiation in *P. falciparum* and broader dispersion of *P. vivax* infections across PCA space, without clearly defined geographic or temporal clusters.

### Parasite relatedness reveals species-specific patterns of geographic connectivity

Pairwise identity-by-descent (IBD) analysis revealed marked differences in parasite relatedness between species, study sites, and collection periods (**Figure 4**). Of 14,867 *P. falciparum* pairwise comparisons, 582 (3.91%) showed IBD >0.50 and 264 (1.78%) showed IBD >0.90. In contrast, among 23,005 *P. vivax* comparisons, only 73 (0.32%) and 28 (0.12%) exceeded these respective thresholds. Relatedness networks became progressively fragmented as IBD thresholds increased, revealing distinct patterns of highly related parasite pairs in each of the two species analyzed (**Figure 4 A, B**).

**Figure 4.**
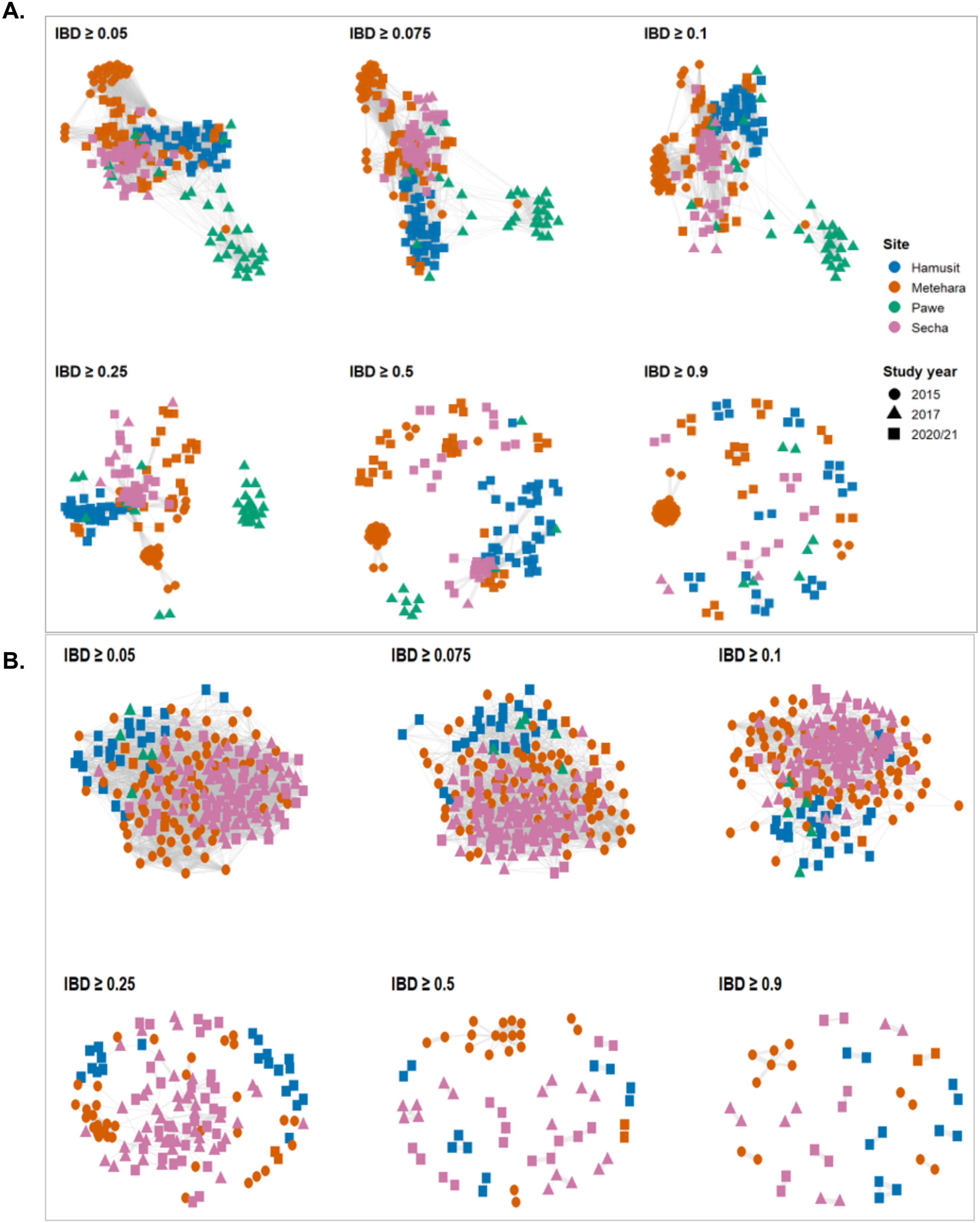
Spatial and temporal patterns of relatedness in *P. falciparum* and *P. vivax* in Ethiopia. (A) *P. falciparum* and (B) *P. vivax* pairwise identity-by-descent (IBD) networks at six thresholds (≥0.05, ≥0.075, ≥0.10, ≥0.25, ≥0.50, and ≥0.90). Nodes represent individual infections, colored by study site and shaped by collection year; edges connect genetically related infections. *P. falciparum* showed distinct clustering in Pawe, west Ethiopia, at IBD ≥0.25, whereas *P. vivax* exhibited increasing geographic clustering at IBD ≥0.25, with no apparent between-site connections at IBD ≥0.50.

For *P. falciparum*, highly related infections were concentrated within specific sites and collection periods. The proportion of pairs within a site with IBD >0.50 was highest in Hamusit (16.7%), followed by Metehara (11.4%), Secha (10.5%), and Pawe (2.22%). At intermediate relatedness (IBD ≥0.25), Pawe formed largely differentiated network components, consistent with its separation by PCA (**Figure 3B**). Despite this differentiation, connections among geographically separated populations remained apparent at intermediate IBD thresholds (**Figure 4A**). Metehara also showed pronounced temporal variation, with near-identical pairs (IBD >0.90) declining from 40.7% in 2015 to 4.44% in 2020/21. At the highest IBD threshold (≥0.90), networks became increasingly fragmented and clear site-specific clustering was less apparent (**Figure 4A**).

In contrast, *P. vivax* exhibited a different pattern of genetic relatedness (**Figure 4B**). At lower IBD thresholds, infections from different sites formed an interconnected network. However, geographic clustering became apparent at IBD ≥0.25 and became more pronounced with increasing relatedness thresholds. At IBD ≥0.50, between-site connections were no longer observed, and highly related infections were confined to individual sites (**Figure 4B**). Within-site pairs with IBD >0.50 were uncommon in Metehara (1.30%), Secha (0.45%), and Hamusit (2.54%), with none observed in Pawe (0/10 pairs). Overall, highly related *P. vivax* infections showed greater geographic restriction, whereas *P. falciparum* exhibited broader between-site connectivity at intermediate IBD thresholds and temporal variation in Metehara (**Figure 4A, B**). To assess the influence of infection complexity on genetic relatedness, we conducted sensitivity analyses comparing all eligible infection pairs with monoclonal-only pairs across six IBD thresholds for each species (**Supplementary Figure S7**).

### Geographic heterogeneity in *P. falciparum* drug-resistance markers

*P. falciparum* variants associated with antimalarial resistance showed substantial geographic heterogeneity (**Figure 5**). The *pfcrt* M74I, N75E, and K76T mutations were highly prevalent in Hamusit, Metehara, and Secha (>90%) but less frequent in Pawe, West Ethiopia. *Pfmdr1* Y184F was widespread, whereas N86Y and D1246Y were uncommon (**Figure 5A**). One of the key artemisinin partial resistance (ART-R) markers, *pfk13* R622I, showed strong geographic localization, occurring in 47.5% of infections in Hamusit (northern Ethiopia, Amhara region), but was not detected at the other three sites; P441L, P574L, and A675V were not detected (**Figure 5B**). Antifolate-resistance mutations in the genes *pfdhfr* and *pfdhps* were also common, but geographically heterogeneous, with several *pfdhfr* and *pfdhps* variants occurring at lower frequencies in Pawe, and *pfdhfr* C59R varying substantially across sites (**Supplementary Figure S8**).

**Figure 5.**
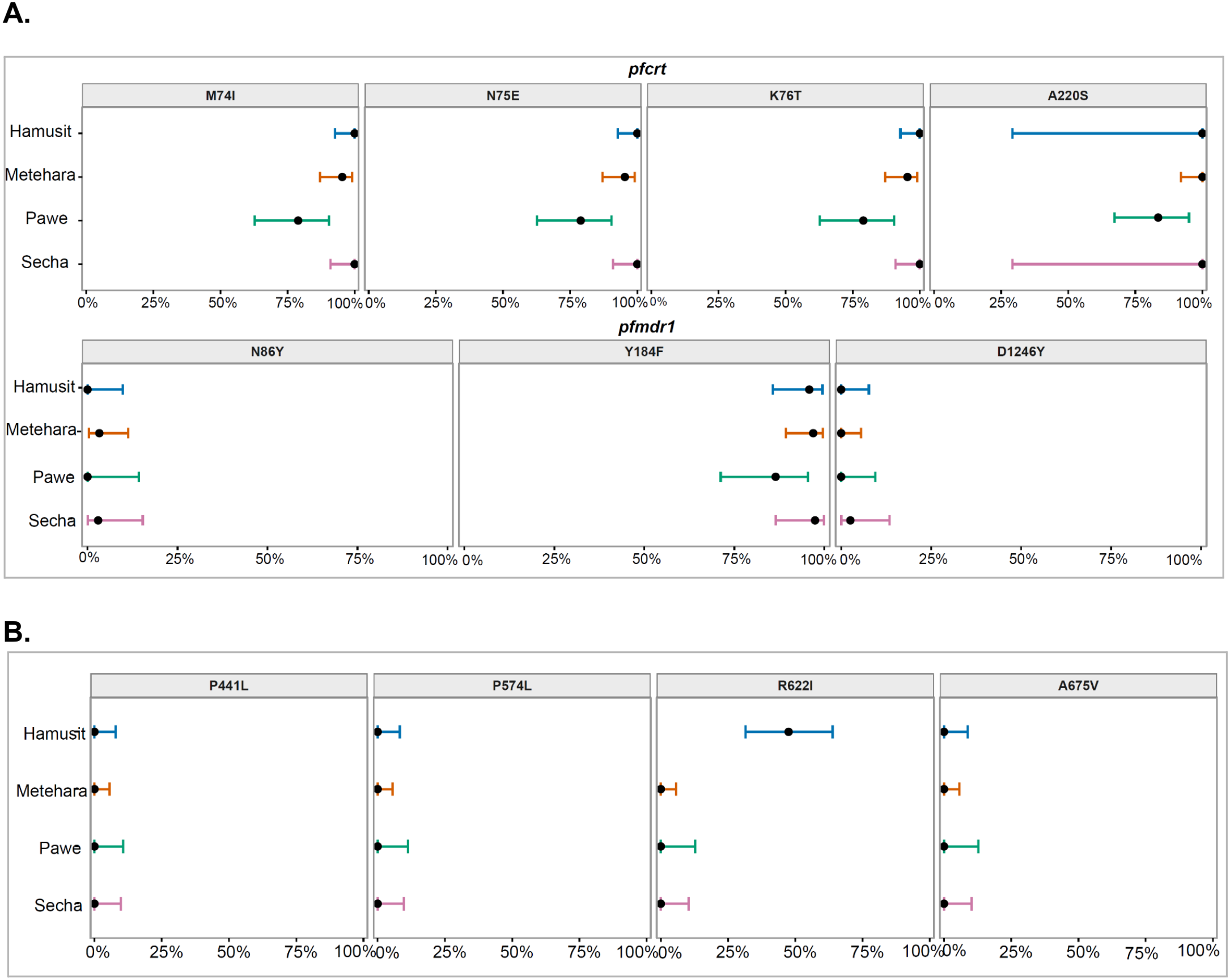
Geographic distribution of *P. falciparum* antimalarial drug-resistance markers in Ethiopia. (A) Site-specific prevalence of *pfcrt* and *pfmdr1* mutations associated with chloroquine and partner-drug resistance. (B) Prevalence of *pfk13* mutations. Black dots indicate mutant prevalence, and colored horizontal lines represent exact 95% binomial confidence intervals. Colors distinguish study sites. We pooled collection years, counted mixed infections with resistance genes as mutant-positive, and excluded missing calls from marker-specific denominators.

### Geographic variation in candidate *P. vivax* drug-resistance markers

Candidate *P. vivax* resistance-associated variants also varied geographically (**Figure 6**). *We detected pvmdr1* F1076L in all successfully genotyped infections, whereas Y976F ranged from about 55% in Metehara to 100% in Pawe. Geographic variation was more pronounced for *pvdhps* A383G, which occurred in approximately 88% of infections in Hamusit and 85% in Pawe compared with 15% in Metehara and 27% in Secha; A553G was not detected at any site. Confidence intervals were wider for several Pawe estimates because of the smaller number of genotyped samples (**Figure 6**).

**Figure 6.**
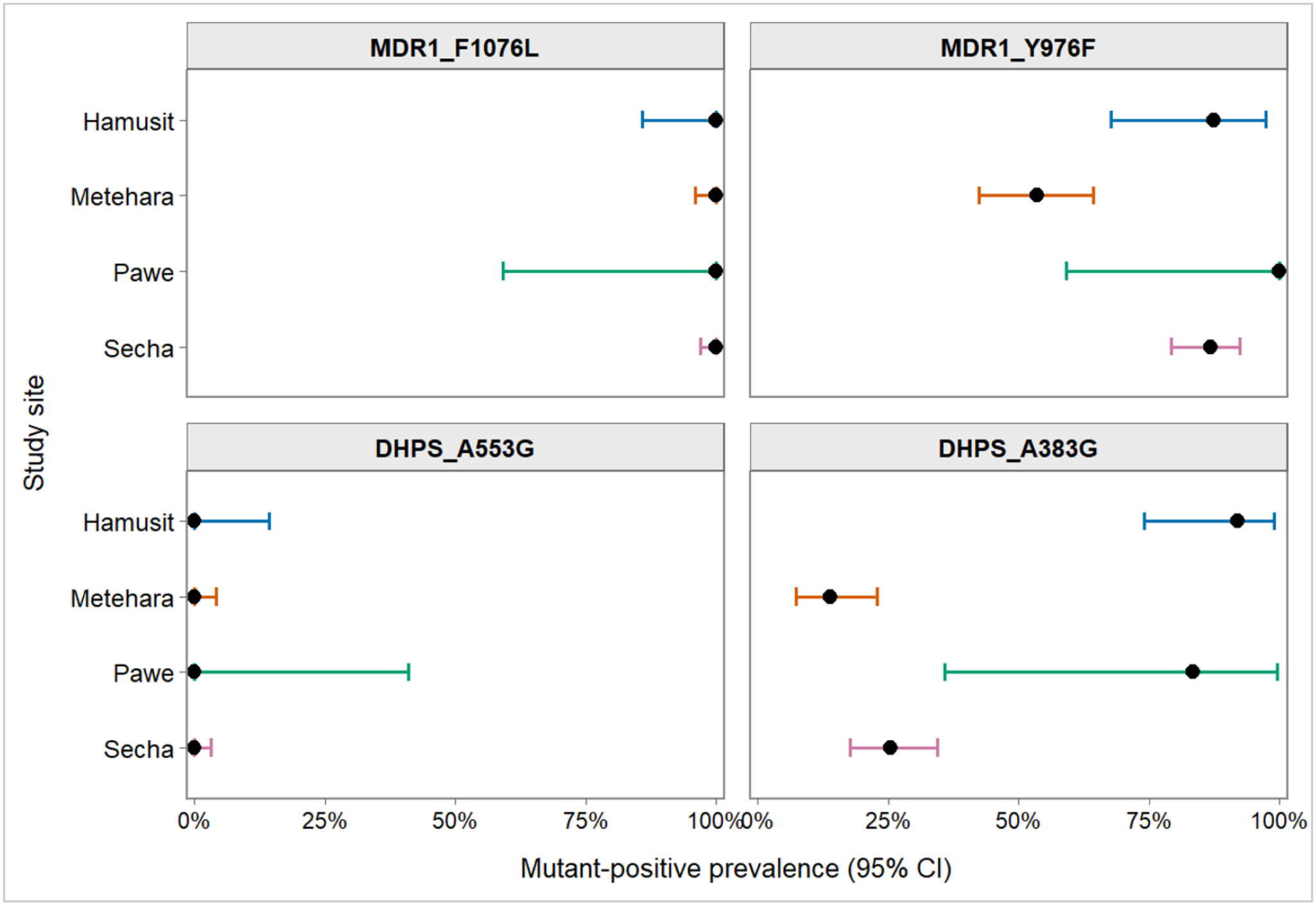
Geographic distribution of candidate *P. vivax* drug-resistance markers in Ethiopia. Site-specific prevalence of *pvmdr1* (F1076L, Y976F) and pvdhps (A553G, A383G) mutations, with collection years pooled. Black dots indicate mutant-positive prevalence; colored horizontal bars represent exact 95% binomial confidence intervals. Colors distinguish the four study sites. Missing calls were excluded from marker-specific denominators, and mixed infections are counted as mutant-positive.

## DISCUSSION

Commonly used genomic metrics varied by species and did not clearly associate with malaria transmission intensity. Instead, COI, genetic diversity, and parasite relatedness likely captured different dimensions of population dynamics in co-endemic *P. falciparum* and *P. vivax*. *P. falciparum* retained broader connectivity at intermediate relatedness thresholds despite local differentiation, while highly related *P. vivax* infections were increasingly geographically restricted. These findings show that interpreting genomic measures of transmission depends on both the metric examined and the parasite species.

COI is commonly used as a molecular indicator of malaria transmission intensity, although species-specific parasite biology may influence this relationship. *P. vivax* exhibited higher polyclonality than *P. falciparum* in Hamusit, Pawe, and Secha, whereas *P. falciparum* showed substantially higher polyclonality in Metehara (84% vs. 53%) despite historically low and unstable transmission. Similar species-specific differences have been reported in Ethiopia ^17^ and Papua New Guinea ^31^

Several biological mechanisms may explain these contrasting patterns. Unlike *P. falciparum*, *P. vivax* forms dormant liver-stage hypnozoites, allowing genetically distinct clones to reappear through heterologous relapses without new mosquito exposure, potentially sustaining polyclonality even under low transmission^32,33^. Early gametocyte development and transmission at low parasite densities may further contribute to *P. vivax* persistence under heterogeneous transmission conditions^27,34,35^. In contrast, *P. falciparum* lacks a dormant liver-stage reservoir, and its complexity is shaped primarily by repeated or simultaneous inoculations and chronic blood-stage infections. Its high polyclonality in Metehara may reflect focal transmission, population mobility, or prolonged multiclonal carriage. Although parasite density and sequencing sensitivity can also affect COI estimates, similar COI estimates in the two species cannot be assumed to represent comparable levels of contemporary transmission.

Population structure and relatedness revealed spatial and temporal patterns that COI alone did not capture. *P. falciparum* populations in Pawe, western Ethiopia, exhibited the highest expected heterozygosity, distinct PCA clustering, and localized relatedness networks, consistent with geographic differentiation reported in previous Ethiopian genomic studies ^36,37^. Despite this differentiation, *P. falciparum* retained connectivity among geographically separated sites at intermediate IBD thresholds, potentially reflecting parasite movement across transmission settings^36–39^. In Metehara, the proportion of near-identical *P. falciparum* pairs declined from 40.7% in 2015 to 4.44% in 2020/21 despite persistently high COI, highlighting how within-host complexity and genetic relatedness capture distinct aspects of parasite population dynamics. However, the substantial overlap among populations and limited variance explained by the first two principal components warrant cautious interpretation. Because the two sequencing assays used independently selected marker panels, absolute *H*e values and PCA variance explained should be interpreted within species rather than compared directly between species.

*P. vivax* exhibited relatively consistent genetic diversity across sites and substantial overlap in PCA, although samples showed considerable dispersion, including a subset from Metehara extending along PC1, consistent with previous observations in co-endemic settings ^17,40^. However, the substantial overlap among populations and limited variance explained by the first two principal components warrant cautious interpretation of geographic and temporal differentiation. In contrast, IBD analysis revealed that highly related parasites became increasingly geographically restricted at higher relatedness thresholds, with no apparent between-site connections at IBD ≥0.50. This suggests that recent shared ancestry was concentrated within local populations even as broader genetic diversity was maintained. Relapse provides one plausible mechanism by which *P. vivax* can maintain genetic diversity and within-host complexity independently of contemporary mosquito transmission; however, these data cannot directly attribute the observed differences in spatial relatedness to relapse. Geographic separation of closely related lineages could also reflect differences in transmission history, parasite movement, sampling, or species-specific marker resolution. Together, these observations illustrate why diversity and relatedness should not be treated interchangeably: a parasite population can retain substantial genetic diversity while the spatial distribution of recent shared ancestry differs considerably. Integrating COI, diversity, and IBD therefore provides complementary information about spatial and temporal transmission dynamics that no single genomic measure captures alone.

Resistance-associated variants also showed substantial geographic heterogeneity. The concentration of *pfk13* R622I in Hamusit aligns with reports of its emergence and expansion in northern Ethiopia ^36,41^, and recent nationwide surveillance also shows geographic heterogeneity in *pfk13* mutations and resistance-associated *pfcrt* backgrounds ^37^. Geographic variation in *P. vivax pvmdr1* and *pvdhp*s variants likewise suggests heterogeneous parasite population histories and potentially differing selection pressures, consistent with previous evidence of selection across the Ethiopian *P. vivax* genome ^42,43^. However, the clinical significance of several candidate *P. vivax* resistance markers remains uncertain. Marker prevalence alone cannot establish treatment failure or ongoing drug selection.

A major strength of this study is the comparative genomic analysis of co-endemic *P. falciparum* and *P. vivax* using geographically overlapping collections, high-resolution amplicon sequencing, and complementary measures of infection complexity, genetic diversity, population structure, relatedness, and drug resistance ^24,27^. Repeated sampling in Metehara and Secha further enabled assessment of temporal variation. However, the retrospective design, unequal sample sizes across sites and years, and limited epidemiological and mobility data constrain interpretation of transmission dynamics. Differences between species-specific marker panels also limit direct quantitative comparisons. The absence of clinical outcomes and relapse histories prevents assessment of drug susceptibility and *P. vivax* recurrence mechanisms.

Together, these findings demonstrate that genomic measures of malaria transmission are not interchangeable across parasite species. COI captures within-host complexity, whereas population diversity and IBD reflect broader and more recent patterns of parasite ancestry and connectivity. Parasite biology and epidemiologic history shape each metric differently. In co-endemic settings such as Ethiopia, integrating these complementary measures provides a more informative picture of transmission than any single genomic metric and avoids treating COI as a universal proxy for transmission intensity.

## Data and Code Availability

Raw sequencing reads generated in this study will be deposited in the National Center for Biotechnology Information (NCBI) Sequence Read Archive (SRA) under BioProject accession number **[PENDING]**. De-identified sample metadata and processed genotype and haplotype datasets will be made available through a public repository **[PENDING]**. All custom scripts used for sequencing quality control, population genetic analyses, drug-resistance marker analyses, and figure generation will be made available through GitHub **[PENDING]**.

## Acknowledgments

We thank the study participants. The following reagent was obtained through BEI Resources, NIAID, NIH: Genomic DNA from *Plasmodium falciparum*, Strain 3D7, MRA-102G, contributed by Daniel J. Carucci.

## Ethics Statement

The study utilized archived biological samples collected and maintained at the Ethiopian Public Health Institute (EPHI). Samples were originally collected under research protocols approved by the EPHI Institutional Review Board (EPHI-IRB) with provisions for secondary molecular analysis. Use of de-identified samples was reviewed by the University of North Carolina IRB (26-3654).

## Author Contributions

Conceptualization: JJJ, AA, JAB

Data curation: CG, HS, AF, JMS, CMH

Formal analysis: AF, CG, JMS

Funding acquisition: AA, JBP, GTa, GTo

Investigation: CG, HS, AF, MT, GJM, BM, DC, GZ, AG, BGB

Methodology: JJJ, AF

Project administration: JJJ, AA

Resources: JJJ, AA, HS, GTa, BGB, GTo

Software and data analysis: AF, CG, JMS

Supervision: JJJ, AF, JBP, AA, GTa, BGB, GTo

Validation: AA, JJJ, AF

Visualization: AF, CG

Writing – original draft: AF, CG

Writing – review & editing: All authors

