## Supplementary material for "Comparative Genetic Epidemiology of Co-Endemic *Plasmodium falciparum* and *Plasmodium vivax* Across Heterogeneous Transmission Settings in Ethiopia": Supplmental Material and Figures

### SUPPLEMENTARY METHODS

#### Molecular species confirmation

Following DNA extraction, malaria parasite species were confirmed using quantitative PCR (qPCR) assays targeting Plasmodium genus-specific sequences (GENUS), *P. falciparum* (Pfvar), and *P. vivax* (Pspp18S). Human RNaseP served as an internal control (**Table S2**) [23]. Supplementary **Tables S1–S5** are provided in the accompanying Excel file.

#### *P. falciparum* MAD4HatTeR sequencing

The number of amplification PCR cycles was determined according to baseline parasite density, following the established MAD4HatTeR protocol. Because nearly all samples had parasite densities exceeding 100 parasites/µL, 15 amplification cycles were used. Following indexing PCR, library quality was assessed using the Agilent High Sensitivity D1000 ScreenTape assay to confirm the expected amplicon size and successful index incorporation (**Figure S1**).

The initial library pool was prepared using 6 µL of each indexed sample, with corresponding baseline parasite densities ranging from 1,000 to 10,000 parasites/µL. Following bead-based purification, the pooled library was assessed using the Agilent High Sensitivity D1000 ScreenTape assay to evaluate primer-dimer removal (**Figure S2**).

The final library concentration was measured using the Qubit dsDNA High Sensitivity Assay Kit and calculated to be 18.7 nM. Because primer-dimer contamination was below the 1% threshold, no additional purification was performed (**Table S3**).

#### *P. vivax* vivaxGEN microhaplotype sequencing

Following indexing PCR, libraries were pooled separately for each of three sample plates using 5 µL of each indexed library. Each pool was assessed before and after bead-based purification using the Agilent High Sensitivity D1000 ScreenTape assay.

Library concentrations were measured using the Qubit dsDNA High Sensitivity Assay Kit. The three pools were then combined proportionally to generate a final library pool with a concentration of 50 ng/µL.

#### Sensitivity of pairwise genetic relatedness to complexity of infection

Given differences in the frequency and extent of polyclonality between *P. falciparum* and *P. vivax* and across study sites, we conducted sensitivity analyses to assess the influence of polyclonal infections on estimates of genetic relatedness. Restricting analyses to monoclonal infections could disproportionately exclude samples from populations with higher complexity of infection (COI), potentially introducing selection bias and reducing geographic and temporal representativeness. Therefore, the primary analysis included both monoclonal and polyclonal infections, using dcifer to estimate genetic relatedness between infections containing multiple parasite clones.

Pairwise identity-by-descent (IBD) estimates were generated separately for each species using quality-filtered diversity markers: 165 MAD4HatTeR loci for *P. falciparum* and 93 vivaxGEN microhaplotypes for *P. vivax*. Drug-resistance loci were excluded to minimize the influence of selection on relatedness estimates. Pairwise comparisons required at least 75% jointly genotyped diversity loci (≥124 loci for *P. falciparum* and ≥70 loci for *P. vivax*). Infections lacking valid COI estimates or corresponding epidemiological metadata were excluded.

For each species, we compared two datasets: (1) all eligible infection pairs, including monoclonal and polyclonal infections, and (2) pairs in which both infections were monoclonal (COI = 1). The monoclonal-only dataset was derived by subsetting the primary dataset without recalculating IBD estimates or allele frequencies. Both analyses used identical marker-overlap criteria, ensuring that differences reflected the composition of included infections rather than changes in the relatedness estimation procedure.

For each dataset, we calculated the proportion of infection pairs with IBD estimates meeting six thresholds (≥0.05, ≥0.075, ≥0.10, ≥0.25, ≥0.50, and ≥0.90). The denominator included all eligible pairs, including those with estimated IBD of zero. At each threshold, we calculated the percentage-point difference between the primary and monoclonal-only analyses by subtracting the proportion of related pairs in the monoclonal-only dataset from that in the primary dataset. Positive differences indicated a higher proportion of related pairs in the primary analysis, whereas negative differences indicated a higher proportion in the monoclonal-only analysis.

Comparisons were descriptive because pairwise IBD estimates were not independent, as individual infections contributed to multiple comparisons. Differences between datasets could also reflect changes in the composition of sampled parasite populations rather than infection complexity alone. All analyses and visualizations were performed in R. Results are presented in **Supplementary Figure S7**.

### SUPPLEMENTARY RESULTS

#### Sequencing performance and quality control of MAD4HatTeR and vivaxGEN assays

We assessed sequencing performance across archived dried blood spot (DBS) samples to evaluate variation in sequencing coverage, locus recovery, and their relationships with parasite density. Both species-specific assays generated multilocus genotypes, although sequencing coverage and completeness varied across samples and collection sites (**Figures S3–S5**). Sequencing coverage differed across sites and collection periods for both species (**Figure S3A,B**). The association between parasite density and mean sequencing coverage was weak and not statistically significant for *P. falciparum* (Spearman $\rho = 0.09$, $P = 0.16$; **Figure S3C**). In contrast, *P. vivax* showed a weak but statistically significant positive association ($\rho = 0.20$, $P = 0.0013$; **Figure S3D**), suggesting a modest relationship between parasite density and sequencing coverage.

For *P. falciparum*, sequencing quality was evaluated across 165 MAD4HatTeR diversity loci (**Figure S4**). Most samples exhibited high locus recovery, with many approaching complete panel coverage (**Figure S4A**). We required successful recovery of at least 124 loci (≥75%) for downstream analyses. Minor haplotypes were retained when supported by at least 25 reads and a within-sample frequency of ≥2% (**Figure S4B**). Sample retention declined as the locus-recovery threshold increased, particularly when complete recovery of all 165 loci was required (**Figure S4C**). Although sequencing completeness was generally high, samples with lower locus recovery were observed across several site–year collections (**Figure S4D**).

For *P. vivax*, sequencing quality was assessed across 93 vivaxGEN microhaplotype loci (**Figure S5**). Most samples showed high locus recovery, with a substantial proportion approaching complete panel coverage (**Figure S5A**). We required successful recovery of at least 80 loci (≥86%) for downstream analyses. Minor haplotypes were evaluated using read-support and within-sample frequency thresholds (**Figure S5B**). Sample retention remained relatively stable across intermediate locus-recovery thresholds but declined when complete recovery of all 93 loci was required (**Figure S5C**). Sequencing completeness varied across site–year collections, with some samples showing substantially reduced locus recovery (**Figure S5D**).

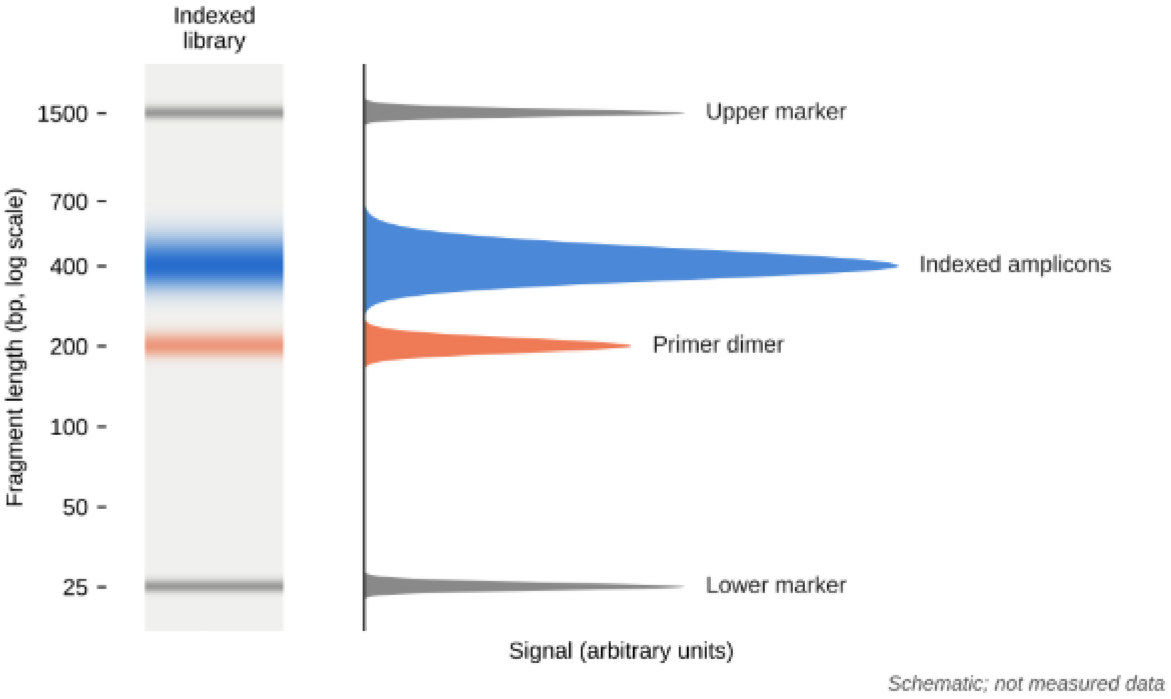


**Figure S1. Idealized post-indexing capillary electrophoresis fragment identification.** A significant, broad peak at 400 bp was confirmed, indicating successful annealing of index primers to sample amplicons.

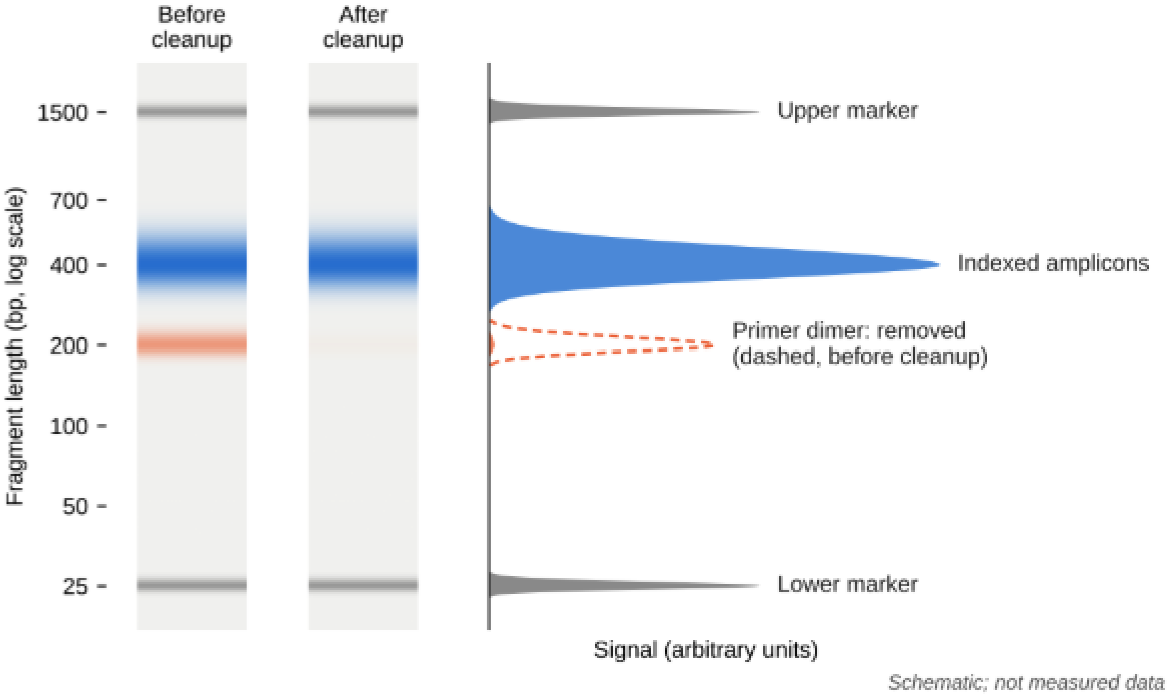


**Figure S2. Idealized post-pooling bead clean capillary electrophoresis fragment identification.** Primer dimers were confirmed to have been successfully cleaned from the pool, indicated by the absence of a peak at 200 bp.

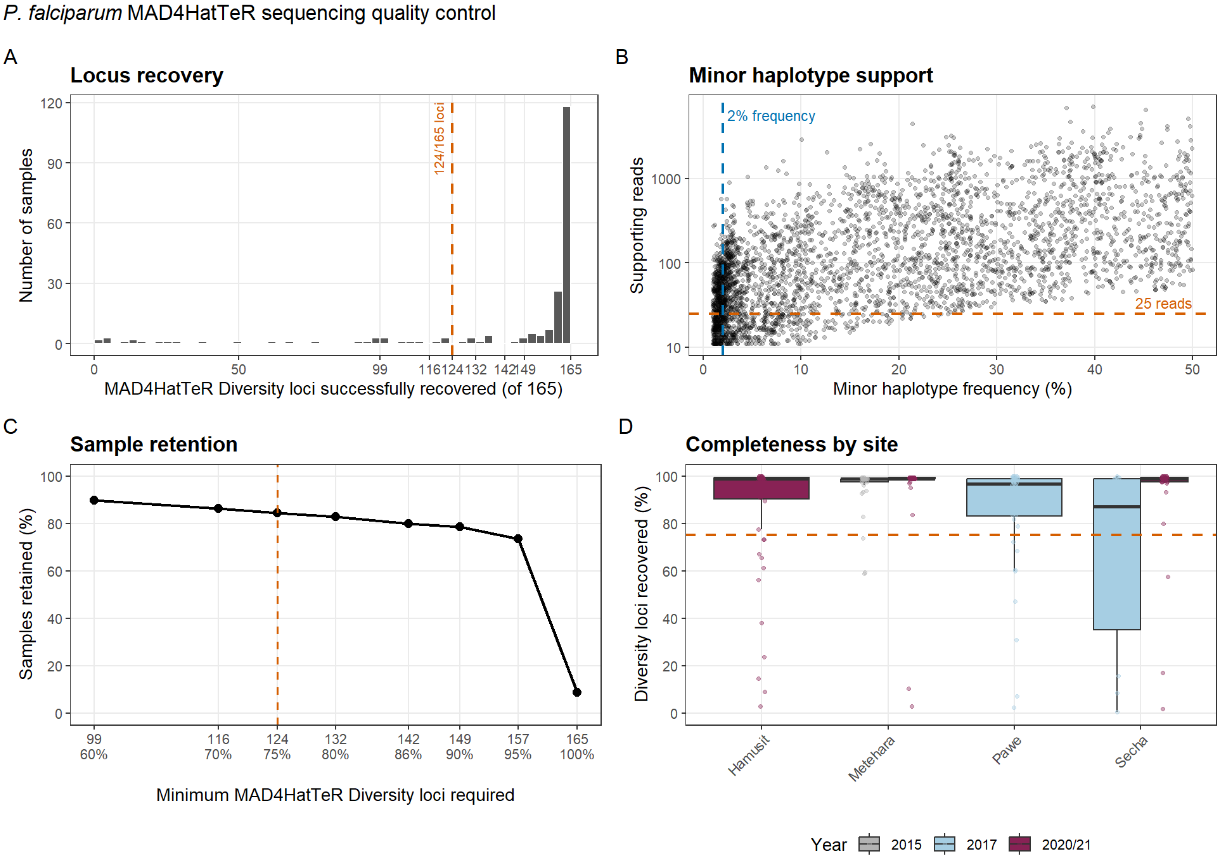


**Figure S3. Sequencing quality control of the *P. falciparum* MAD4HatTeR diversity panel.** (A) Distribution of successfully recovered loci among 165 targets. (B) Minor-haplotype frequency and supporting read counts, with the 2% frequency and 25-read thresholds indicated. (C) Sample retention across alternative locus-recovery thresholds. (D) Sequencing completeness by collection site and year. Dashed orange lines indicate the minimum 124-locus (75%) recovery threshold.

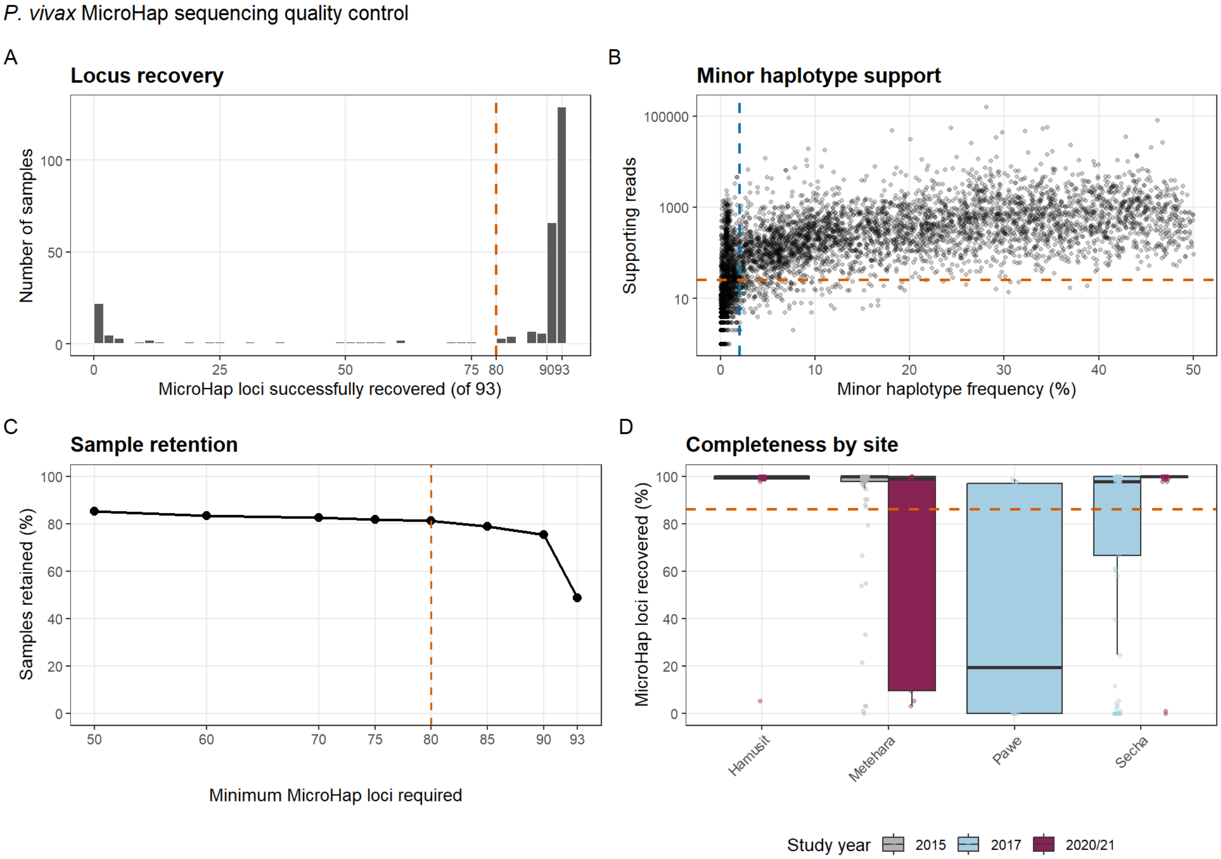


**Figure S4. Sequencing quality control of the *P. vivax* microhaplotype panel.** (A) Distribution of successfully recovered loci among 93 targets. (B) Minor-haplotype frequency and supporting read counts, with the filtering thresholds indicated. (C) Sample retention across alternative locus-recovery thresholds. (D) Sequencing completeness by collection site and year. Dashed orange lines indicate the minimum 80-locus (86%) recovery threshold.

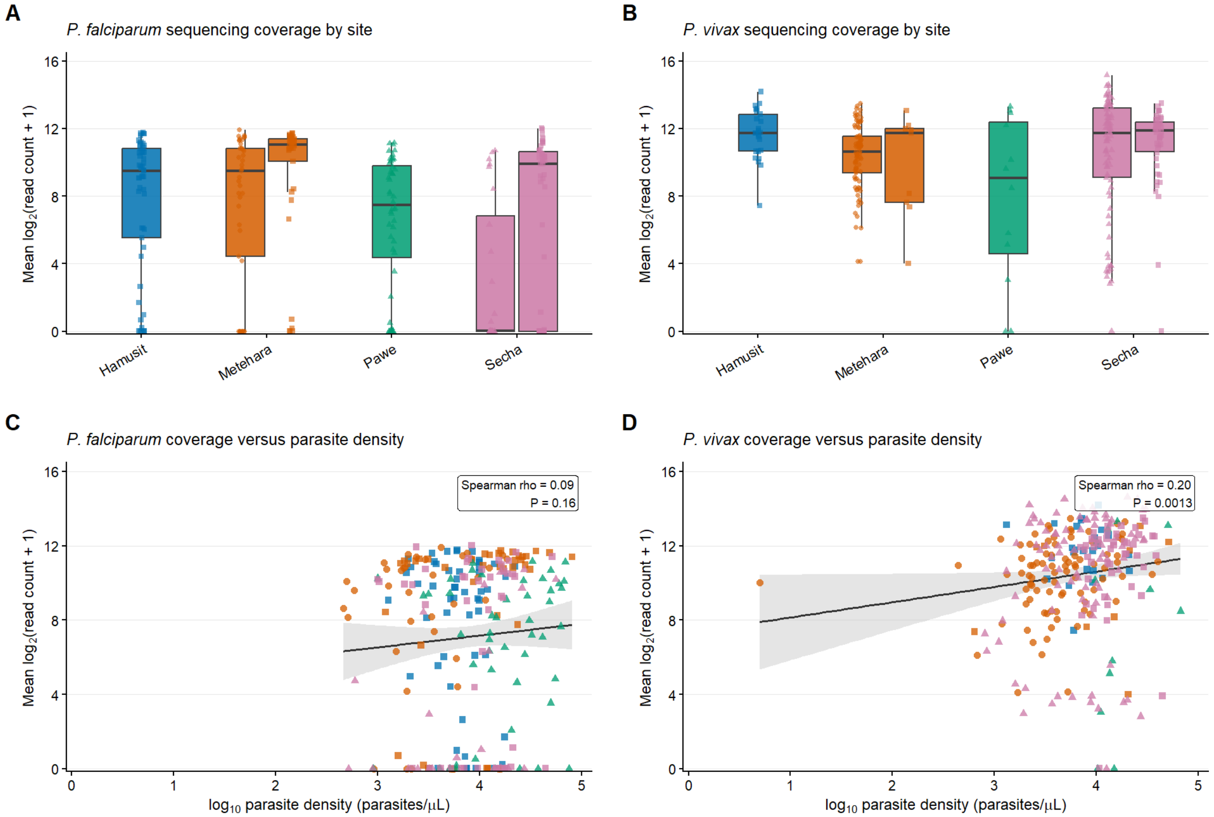


**Figure S5. Sequencing coverage and parasite-density associations in *P. falciparum* and *P. vivax*.** (A,B) Distribution of mean $\log_2$(read count + 1) across collection sites for *P. falciparum* and *P. vivax*, respectively. (C,D) Associations between $\log_{10}$-transformed parasite density and sequencing coverage. Points represent individual samples, colored by site and shaped by collection year. Solid lines and shaded areas indicate fitted linear regressions and 95% confidence intervals, respectively. Spearman correlation coefficients and P values are indicated.

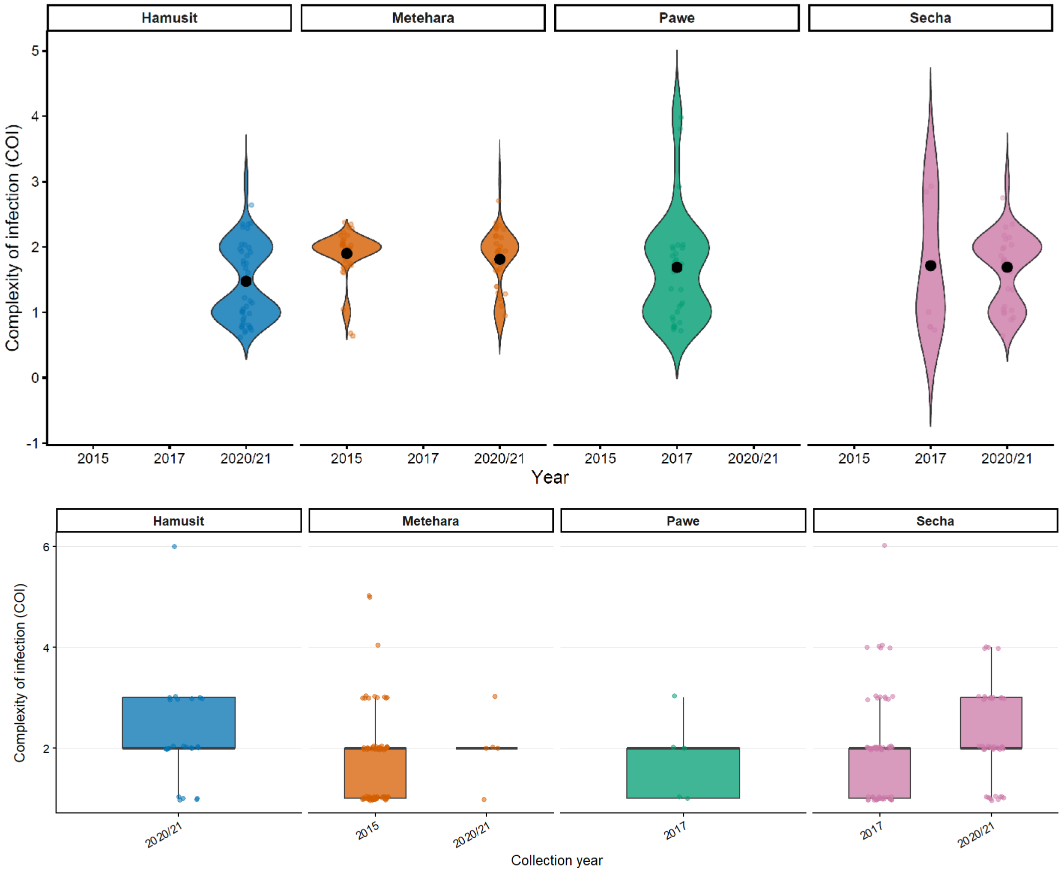


**Figure S6. Temporal variation in complexity of infection across Ethiopian study sites.** Year-stratified COI distributions for (A) *P. falciparum* and (B) *P. vivax*. Violin plots show the distribution of COI across available site–year collections, with individual points representing infections and black points indicating mean COI. Colors distinguish study sites.

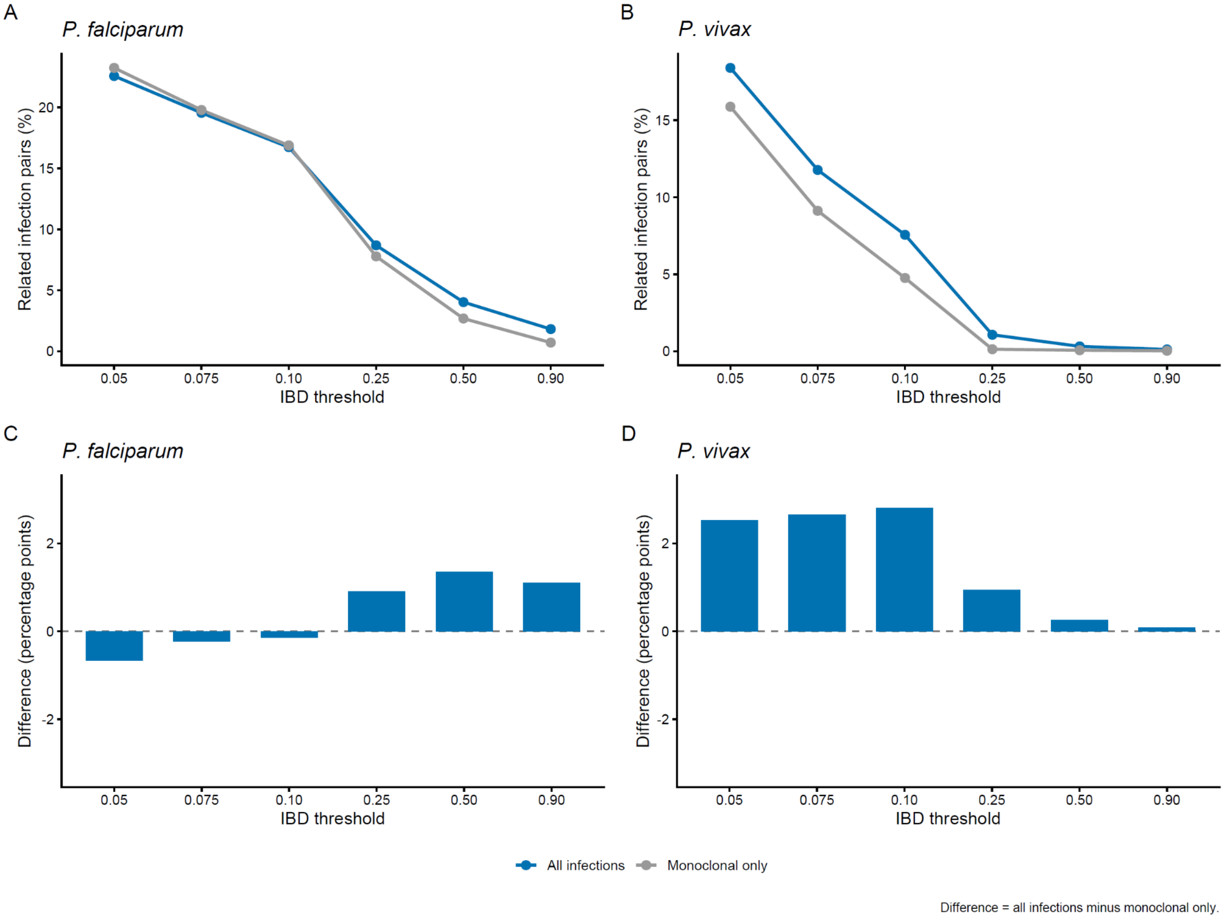


**Figure S7. Sensitivity of pairwise genetic relatedness estimates to within-host infection complexity in *Plasmodium falciparum* and *Plasmodium vivax*.** (A–B) Proportion of infection pairs meeting six identity-by-descent (IBD) thresholds (≥0.05, ≥0.075, ≥0.10, ≥0.25, ≥0.50, and ≥0.90) for *P. falciparum* (A) and *P. vivax* (B), comparing the primary analysis including both monoclonal and polyclonal infections (blue) with the sensitivity analysis restricted to monoclonal infections (COI = 1; grey). (C–D) Differences in the proportion of related infection pairs between the primary and monoclonal-only analyses for *P. falciparum* (C) and *P. vivax* (D), expressed in percentage points. Positive values indicate a higher proportion of related pairs in the primary analysis, whereas negative values indicate a higher proportion in the monoclonal-only analysis. The horizontal dashed line indicates no difference between analyses. Both analyses used identical species-specific marker sets, allele-frequency estimates, and pairwise marker-overlap criteria. All eligible pairwise comparisons, including pairs with zero estimated IBD, were included in the denominators.

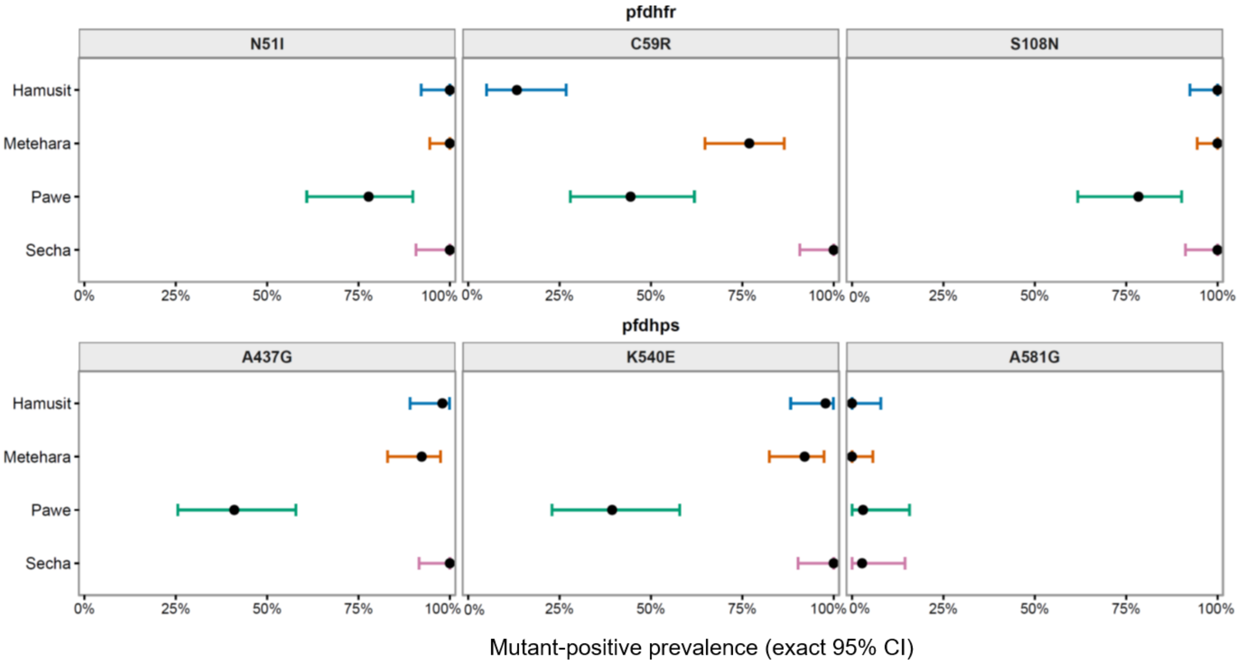



**Figure S8. Geographic distribution of sulfadoxine–pyrimethamine resistance-associated markers in *P. falciparum*.** Site-specific prevalence of mutations in *pfdhfr* (N51I, C59R, and S108N) and *pfdhps* (A437G, K540E, and A581G) across four Ethiopian study populations. Black points indicate mutant-positive prevalence, and horizontal lines represent exact 95% binomial confidence intervals. Colors distinguish Hamusit (blue), Metehara (orange), Pawe (green), and Secha (pink). Collection years were pooled within sites. Mixed infections containing the mutant allele were considered mutant-positive. Marker-specific denominators include only infections with informative genotype calls.
